# Mapping Local Field Potentials of Bipolar Subthalamic Recordings

**DOI:** 10.64898/2026.12.29.26371682

**Authors:** K. Butenko, J.K. Behnke, J. Roediger, B. Al-Fatly, J. Kaplan, M.S. Tuncer, J. Schikora, A.A. Kühn

## Abstract

Bipolar recordings of subcortical local field potentials (LFP) provide a unique spatial insight into electrophysiological states of deep brain nuclei. We developed a spatial mapping approach that explicitly accounts for the bipolar configuration of recordings and validated it using synthetic data. Next, we applied it to LFP recordings conducted in 57 Parkinson’s disease patients treated with deep brain stimulation of the subthalamic nucleus (STN). Specifically, chronic state power was acquired in theta, alpha, beta and high-gamma frequency bands and spatially mapped, with the accuracy evaluated at both group and lead levels. The bipolar mapping approach outperformed the monopolar approximation across the frequency bands. Beta power localized to the dorsolateral STN, while other bands peaked elsewhere. Spatial correlation profiles across leads also enabled detection of virtual misplacements. The presented approach allows a clear spatial interpretation of bipolar LFPs, with potential applications in lead localization, adaptive programming and subcortical surgical targeting.

## Introduction

Utilization of intracranial electrophysiological biomarkers has demonstrated encouraging results in a variety of neurological disorders ^1–4^. A common approach to obtain such markers is to use bipolar recordings of local field potentials (LFPs) around the implanted lead. The advantage of such recordings is that they reflect local neural activity and are less affected by distant low-frequency oscillations and volume conduction in comparison with the “monopolar” recordings referenced to a remote electrode ^5,6^. Therefore, this approach may provide a more specific description of local neural activity. However, spatial mapping of bipolar recordings is not straightforward, since one channel reflects neural activity from two relatively adjacent and possibly overlapping recording sites. While common (re-)referencing, e.g., to the contralateral electrode, could partially address the issue, it might not be suitable for group-level studies due to the difference in the reference location and subject-specific neural activity around it.

Here, we present a concept of voxelwise-referenced differential maps. The main idea behind the concept is to create a statistical map that reflects a signal change in the region of interest referenced to each voxel in this region. In other words, instead of one map without explicit reference, we generate multiple maps of signal gradient corresponding to multiple reference positions. This approach has three crucial advantages. First, it avoids any implicit assumptions regarding the reference electrode facilitating group-level analyses. Second, it prevents the information loss, occurring due to reference “averaging” in monopolar approximations, in turn, increasing the predictive power of the statistical model. Third, the generated differential maps are easily interpretable (spatial distribution of the signal in relation to a point in space), which is not the case for “monopolar” approximations (the reference is averaged out) or for re-referenced recordings (due to variability in the reference location across leads). The simple interpretability of these inherently “bipolar” maps allows a straightforward search for potentially informative recording channels in both pre- and postoperative routines.

Using this method, we first evaluated its performance and spatial accuracy on synthetic data, but with the recording topography defined by actual clinical implantations for deep brain stimulation (DBS). Next, we applied the method to spatially map power in theta (4–8 Hz), alpha (8–13 Hz), beta (13–35 Hz) and high gamma (60–90 Hz) bands acquired in 57 patients using bipolar channels of chronically implanted DBS leads. The mapping revealed the highest beta power gradient across the dorsolateral STN along the DBS trajectory, while for the other bands the highest gradients localized elsewhere (for the theta and high gamma bands) or did not have a specific localization (the alpha band). Furthermore, leadwise correlation profiles of observed and estimated signals across recording channels contained relevant spatial information. Specifically, they allowed us to identify an intentionally introduced (virtual) misplacement of leads, for which beta-based model tended to perform best. For the analyzed bands and across tested metrics, the bipolar mapping approach consistently outperformed the “monopolar” approximation, underscoring its potential utility for DBS planning, lead localization and adaptive programming.

## Methods

The procedure for spatial mapping of bipolar LFPs is briefly presented in *Fig. 1*. The recorded signal reflects a spatially weighted mixture of nearby neural activity, with sources closer to the contact contributing more strongly than distant ones. The spatial extent of the neural activity recorded by a contact can be described by a recording field defined based on the theorem of reciprocity ^7^. By analyzing paired recording fields of bipolar channels using explicit spatial referencing, a statistical map is obtained that describes the signal distribution from the perspective of every point in the analyzed domain. The spatial referencing constitutes the fourth dimension of the map, and sampling it with recording fields provides contact-referenced 3-D distributions, signal estimates and other metrics. For further methodological details on spatial bipolar LFP mapping, as well as conceptual validation on synthetic data, please refer to *Suppl. Material: Bipolar Maps*. Preprocessing, modeling and statistical routines used in this study were implemented in the openly available Python-based pipeline Bipolar Spatial Signal Mapper (BSS-mapper, https://github.com/Kinway25/BSS-mapper.git). Results produced by the pipeline are summarized in an HTML report, with an optional visualization provided by the BrainDeer software (https://netstim.github.io/braindeer-docs), see an example report in *Suppl. Material: Mapping Report*.

### Participants

A total of 67 patients, diagnosed with Parkinson’s disease, underwent bilateral surgical implantation of B33005 SenSight™ directional leads into the subthalamic nucleus and received Percept™ implantable pulse generators (IPGs; Medtronic, Minneapolis, MN, USA) at Charité – Universitätsmedizin Berlin as described previously ^8^. This study received approval from the ethics committee of the Charité – Universitätsmedizin Berlin (EA2/256/20) and adhered to the principles of the Declaration of Helsinki. All patients provided written informed consent.

### Lead reconstructions

To allow a group-level neuroimaging analysis, leads across all patients were reconstructed in the common ICBM 2009b Nonlinear Asymmetric space using the standard workflow of the Lead-DBS toolbox ^9^. First, each patient’s postoperative CT images were linearly co-registered to their preoperative MRI data. Additionally, a brain shift correction was applied for subcortical regions to account for possible pneumocephalus. Lead trajectories were identified based on the CT artifact ^10^ and their orientations were manually defined based on the marker artifact. Finally, a nonlinear registration of patient’s MRI data to the template space was conducted using Advanced Normalization Tools (ANTs ^11^). For the analyzed recordings, no hemisphere-specific bias was expected, and thus left leads were asymmetrically mirrored to the right hemisphere, effectively doubling the sample size.

**Figure 1:**
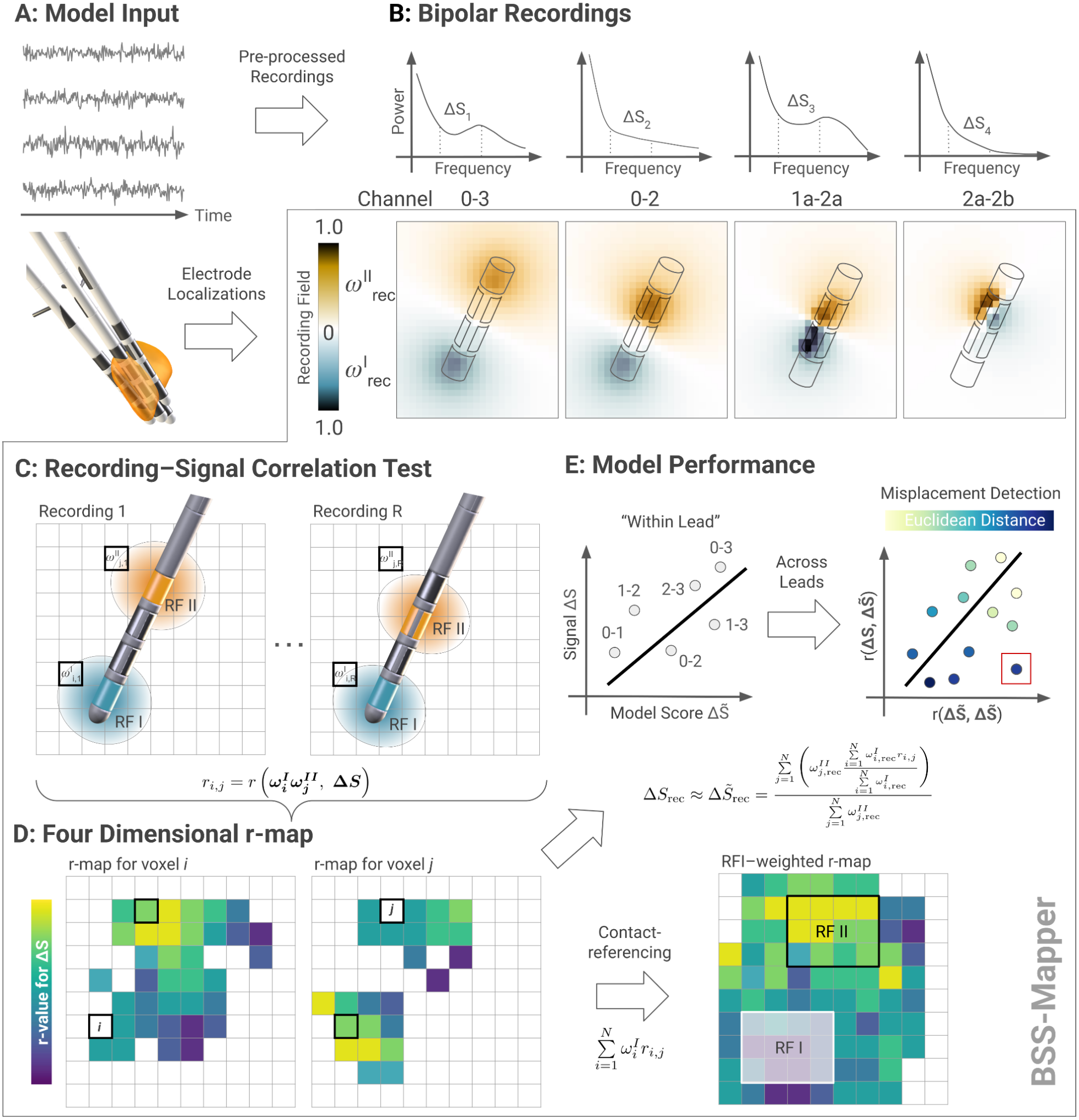
Key components for spatial mapping of bipolar recordings. **A:** Two data inputs are required: pre-processed signals, where each recording is described by a scalar value, and localizations of contacts used for the recordings. **B:** Examples of bipolar recordings for different channels of a directional DBS lead. In this case, each recording configuration was associated with the power in the band of interest, but other scalar metrics can be used, e.g., peak power or epileptogenicity index. **C:** Each recording is described by two recording fields. Voxels farther away from the contacts contribute less to the recorded signal, e.g., 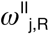 in recording R. **D:** Computing correlations across voxels in a pairwise fashion produces pairwise symmetric maps, see voxels i and j. Note that some voxels are empty, i.e., they are not analyzed due to an insufficient number of recordings with considerable recording weights. This restriction is necessary to avoid model overfitting. By integrating these voxelwise-referenced maps across a recording field, a 3-D contact-referenced map is obtained that shows the spatial distribution of the signal in relation to this contact. **E:** These statistical maps can also be used to compute a model score, i.e., an estimate of a bipolar recording ΔS_rec_, based on the distribution of its recording fields. To quantify the model performance, correlation between signals and model scores are computed. For the analyzed cohort, these correlations were used to identify potentially misplaced leads (highlighted here in red).

### Electrophysiological data acquisition

Recordings were performed via the implanted Percept™ system in DBS- and medication-off state at one session after 2–23 months (mean ± SD: 10±5 months) postoperatively, while patients were comfortably seated at rest. Stimulation was turned off 30 minutes in advance, and dopaminergic medication was withdrawn at least 12 hours before the recording. Neurophysiological data were recorded from 15 bipolar channels per lead using the BrainSense™ Survey mode of the IPG (250 Hz sampling rate, 1 Hz high-pass filter). Approximately 20 seconds of bipolar LFPs were recorded per lead in three groups: six channels combining two levels (interlevel rings: 0–1, 0–2, 0–3, 1–2, 1–3, 2–3), three channels between segments of the same direction but different levels (interlevel segments: 1a–2a, 1b–2b, 1c–2c) and six channels between segments of the same level (intralevel segments: 1a–1b, 1b–1c, 1a–1c, 2a–2b, 2b–2c, 2a–2c). Recordings were exported in JSON format for offline analysis.

### Signal processing

LFPs were visually screened for movement and ECG-like artifacts. Spectrograms were computed using short-time Fourier transforms with Hanning windows of one-second length and 50 % overlap. Power spectral density was averaged over the full recording duration. For each recording, power in the theta (4–8 Hz), alpha (8–13 Hz), beta (13–35 Hz) and high gamma (60–90 Hz) bands was normalized by the total power in the 1–100 Hz range.

### Statistical methods

For each voxel pair, Pearson’s correlation of bipolar recording fields and the corresponding band power was computed to create a 4-D differential *r-*map (*X × Y × Z × N*, see *Fig. 1, panels C* and *D*). Specifically, the pair of voxelwise field values of each recording were multiplied and correlated with the power, with the assumption that a higher power would be observed when one of the recording contacts resided closer to the neural source, while the other was distant from it. On the other hand, if both contacts were distant from the source or close to it, the channel would record lower power. To reference this statistical map to an arbitrary spatial entity, e.g., a recording field of a contact or an anatomical structure, *r-*maps of individual voxels were weighted by their values in this entity and summed up.

Since the model was created in a highly parameterized voxel space, a 10-fold (subject-level) cross-validation was used to prevent overfitting and obtain all statistical results. To quantify the relationship between recorded signals and their model scores, Pearson’s correlation was reported. The corresponding *p-*values were computed based on a permutation test. For that, recorded signals were permuted across leads within the same channel types, and the spatial mapping was recomputed. This was repeated 1000 times, and the *p-*value was then defined as (*k*+1)/1001, where *k* is the number of permuted *r-*values above the original *r-*value. Further analyses were conducted only for frequency bands whose correlation was significant.

Since the model score is an abstract correlation-based metric, it was linearly transformed to the signal estimate defined in the range of the actual signals when evaluating model residuals. For comparison, a “monopolar” model was computed, where a recording field was placed at the center of the channel as in previous LFP mapping studies for DBS ^12–14^ (not to be confused with remote “monopolar” referencing). A two-tailed Wilcoxon signed-rank test was used to compare the models by 1) per-lead averaged residuals and 2) “within lead” correlations of the recorded signal and its estimate; the Holm–Bonferroni correction was applied to account for multiple testing. To evaluate whether the relationship between the signals and the estimates was driven by the recording channel configuration, a “naive” channel model was fitted based on six intercepts: one for each channel type, defined by the geometry and contact spacing. For this model, the statistical significance of the correlation between signals and model scores was computed based on random permutations across all recordings.

For the subsequent spatial analyses, only ring channels were used. First, some leads in our study lacked either segmented or ring channels due to movement and ECG-like artifacts. Second, the orientation of segmented leads relative to other segmented leads cannot be simply described by Euclidean distance and requires a more complex distance metric. Finally, ring channels have a larger spatial separation, allowing potentially better discrimination between leads. It is important to note that the analysis still used model scores obtained based on spatial mapping of all recordings, including segmented channels.

To evaluate whether the model encodes actual spatial information in the context of the lead localizations, a correlation-based misplacement-detection analysis was conducted (using model scores obtained from the 10-fold cross-validation). Leads that had an (unexpected) inverse correlation of the signal with their own model score were considered “noisy” and excluded from further analysis. For the remaining leads, Pearson’s correlation was computed between model scores of every lead across the ring channels (adjacency score), resulting in a symmetric correlation matrix (adjacency matrix). This matrix reflected the adjacency of analyzed leads in the model space. Pearson’s correlation was also computed between model scores and signals recorded at every lead (mapping score), resulting in an asymmetric matrix (mapping matrix). This matrix reflected the group-level accuracy of the model with leads located closer (in the model space) expected to have a higher correlation and vice versa. Using these matrices, a recorded signal could be evaluated not only against its own model score (obtained for a specific lead localization), but also against other leads, providing a regularized spatial estimate (see *Fig. S6*). The previously described permutation test was applied to test significance of Pearson’s correlation of adjacency scores with mapping scores and with interelectrode Euclidean distances.

For misplacement detection, a conditional null model was created based on a linear regression of signals on their estimates (across all leads except the tested one). The obtained coefficients and randomly sampled residuals were then used for a bootstrap simulation (*N* = 5000). For each bootstrap replicate, a misplacement score was computed using residuals of a linear regression of the mapping scores on the adjacency scores. The tested lead was then “misplaced” by substituting its model estimate with the estimate of a lead located at least *L* mm away. Three misplacement levels *L* were highlighted: 1.45, 2.14 and 2.62 mm, which are the maximum distances at which every lead had at least 25, 10 and 5 “pairs”, respectively. Analogously to the bootstrap, a misplacement score was computed and compared to the null distribution. If this score was larger than 95% of the bootstrap replicates, the misplacement was considered “detected”. Finally, for each lead, a one-sided exact binomial test of the detection rate against the nominal 5% was conducted with Benjamini–Hochberg correction for multiple comparisons (number of “misplaced” leads across three levels). Note that the misplacements are not fully independent, so the effective number of trials per lead is lower than the number of tested misplacements, and the binomial tests should be interpreted as a descriptive per-lead summary rather than as exact inference. For further methodological details on the analysis, please refer to *Suppl. Material: Misplacement Analysis*.

## Results

### Demographics and outcomes

This study included 67 Parkinson’s disease patients (20 female) treated with bilateral subthalamic DBS at Charité—Universitätsmedizin Berlin, with an average age of 62 ± 8 years and a disease duration of 10 ± 4 years. For further details on demographics, please refer to *Suppl. Table 1*: Cohort Data. Two patients were excluded due to imaging artifacts that did not allow an accurate lead reconstruction. Eight patients were excluded due to ECG-like artifacts. In most cases, these artifacts did not exhibit clear properties of a common mode signal across lead channels, implying a possible vascular origin. Attempts to remove these artifacts led to large changes and channel-specific biases in power. Since this study does not focus on the artifact removal problem, and since the spatial mapping hinges on channel-wise comparison of recorded signals, the affected recordings were discarded. Apart from the previously excluded eight patients, in whom these artifacts were observed across all recording groups at both leads, affected recordings were also identified and discarded in the remaining patients. For the number of channels used per patient and lead, see *Suppl. Table 1*: Cohort Data. The final dataset comprised 1125 recordings from 101 leads and 57 patients.

### Mapping of beta power

All leads were localized in the subthalamic region, see *Fig. 2A*. On the one hand, this low spatial variance confined the extent of the electrophysiological mapping. On the other hand, it provided a high sampling density. Acquired LFP recordings were spatially analyzed using the described mapping methods. The model’s hyperparameters, such as *N-*map and high-pass field/exposure thresholds, were estimated based on synthetic data (see *Suppl. Material: Bipolar Maps*) and then applied to map the recorded beta band power. The bipolar mapping yielded the highest correlation (see *Fig. 2B*), and the model’s residuals were significantly lower compared to the monopolar and channel-based mapping (Wilcoxon signed-rank *p* < 0.005 and *p* < 0.005, respectively, with Holm–Bonferroni correction for two tests across three frequency bands; the alpha band was not tested, see below).

Figure 2C shows examples of voxelwise-referenced *r-*maps of the beta band power. When the reference voxel is located within the motor STN (as defined in ^15^), the map has a non-specific spatial distribution of the elevated power. On the other hand, maps referenced to voxels outside of the motor STN tend to show increased power in this functional subregion of the nucleus. When referencing the *r-*map to the motor STN, a specific beta power distribution is revealed with the peak at its lateral border (see Fig. 2C*, lower panel*). Visualization of the beta power and the corresponding model score across all channels also revealed a specific spatial pattern of the latter, but not the former (Fig. 2E), implying a regularization property of the model.

**Figure 2:**
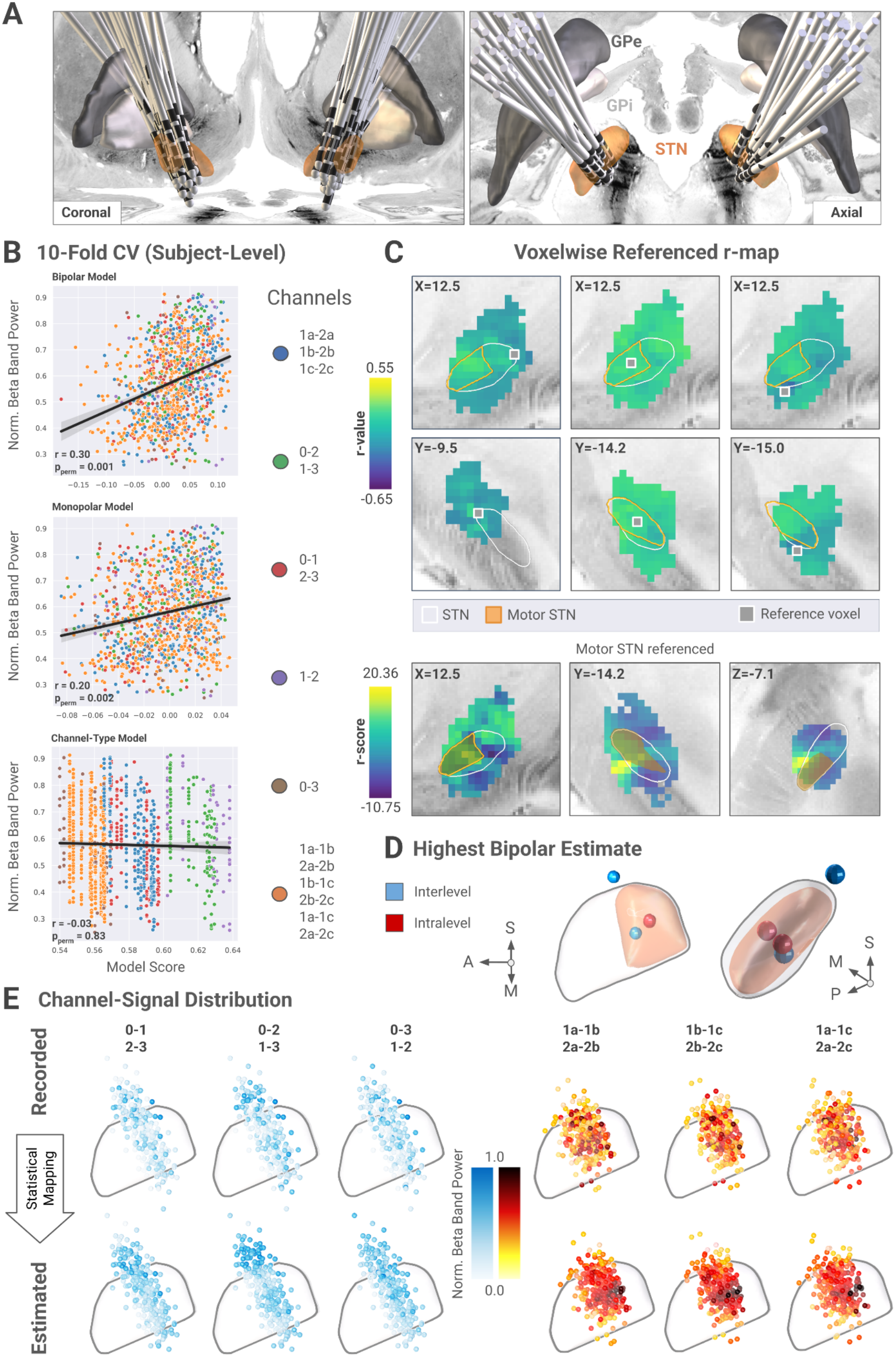
Spatial mapping of beta band power recorded via 101 STN-DBS leads in 57 Parkinson’s patients. **A:** Lead reconstructions confirmed consistent implantation trajectories through the subthalamic region. All patients were implanted with Medtronic SenSight™ B33005 leads. **B:** Group-level correlation of the beta band power and the model score computed in a 10-fold cross-validation. For comparison, correlations obtained based on the “monopolar” and “naive” channel-based mapping are shown. **C:** Voxelwise-referencing of the differential r-map. This statistical map shows how beta power varies across space relative to a given reference voxel. To visualize signal distribution relative to an arbitrary volume, e.g., the motor STN, the r-map is integrated across reference voxels within the volume yielding an r-score. **D:** Location of bipolar channels (two spatial points) with the highest model score. The localization to the motor STN suggests that the standard lead placement might be optimal for a treatment based on beta power sensing. **E:** Location of bipolar channels color-coded by the corresponding recorded and estimated normalized beta power. Statistical mapping served as a spatial regularization of the recorded beta power and suggested increased gradients within the motor STN for intralevel channels and between the STN and its dorsal border for interlevel channels.

A large variance was observed for lead-level correlations (computed for every lead with at least six analyzed recordings), which were, however, significantly higher than those obtained from the monopolar and the channel-based models (see Fig. 3A, Wilcoxon signed-rank *p* < 0.05 and p < 0.05, with Holm–Bonferroni correction). For the misplacement detection, only leads with available ring channel recordings were included: 63 leads across 42 patients. Furthermore, 10 leads (across nine patients), where the model scores were inversely correlated with their own recordings, were considered noisy and excluded from further analysis. Note that all lead reconstructions were thoroughly examined prior to the mapping and no apparent localization errors were revealed; the inverse correlation might thus be attributed to other factors (see *Discussion*).

For the remaining leads, adjacency scores (correlation of model scores) and mapping scores (correlation of model scores with recorded signals) were computed across the ring channels. An expected inverse correlation was observed for Euclidean distances between the leads and their corresponding adjacency scores (excluding entries on the main diagonal, see Fig. 3B, r = -0.69, *p_perm_* = 0.009*; r = -0.65*, *p_perm_* = 0.016 when the 10 inversely self-correlated leads were kept). This confirmed that the model-based adjacency of the leads could explain a considerable portion of variance in the Euclidean space. Furthermore, the adjacency scores were correlated with the mapping scores (*r* = 0.65, *p_perm_* = 0.008; see Fig. 3C*; r = 0.48*, *p_perm_* = 0.001 when the 10 inversely self-correlated leads were kept). Note that the permutation test also excluded inversely self-correlated leads, when the corresponding correlation was tested.

**Figure 3:**
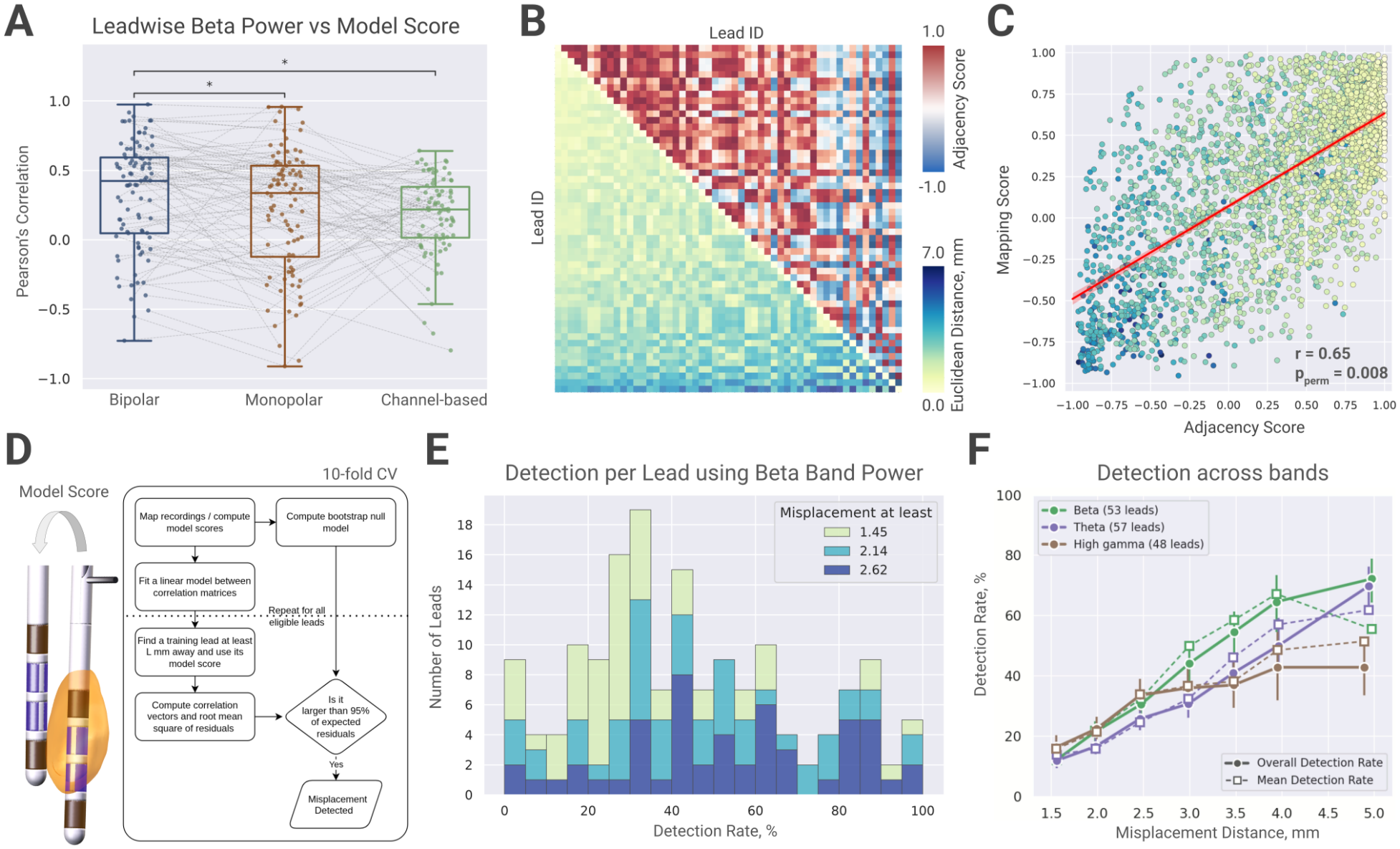
Leadwise analysis of model performance for spatial encoding. **A:** Correlations of recorded beta power and the corresponding model score across each lead’s channels based on the bipolar, monopolar and channel models (computed in the 10-fold cross-validation). The Wilcoxon signed-rank test showed that correlation coefficients of the bipolar model were significantly higher, p < 0.05, with the Holm–Bonferroni correction for two tests across three frequency bands. **B:** Heat map of Euclidean distances between leads (lower left) and correlation of their model scores across ring channels (adjacency score, upper right). Note that the inverse relationship is expected: the farther the leads are apart, the less similar their model scores are. The heat map was ordered by the mean distance between the leads. **C:** Correlation of adjacency and mapping scores across the leads. Note that the data points are not independent from each other. **D:** Flowchart of the misplacement detection algorithm. **E:** Histogram of detection rates at the three misplacement levels. **F:** Detection rates across the analyzed bands for actual misplacement distances (binned in 0.5 mm intervals). The overall rate was computed by pooling detections across all leads and the mean rate is the average of per-lead detection rates. Note that the detection rates at larger distances were computed on fewer misplacements.

Next, based on the 10-fold cross-validation results, a null distribution of misplacement scores was computed using the bootstrap-based approach. Each lead was virtually “misplaced”, its misplacement score was computed (as previously described; also see a flowchart in Fig. 3D), and compared to the null distribution. As expected, the detection rates were higher for higher misplacement levels, and the overall detection at ∼1.5 mm misplacement was ∼15%, while for 5 mm it reached ∼70%, see Fig. 3*, panels E* and *F*. The performance was highly variable, ranging from leads whose misplacements were never detected, even at the highest level, to leads with a detection rate of 95.9% already at the lowest level (see *Fig. S7*). The binomial test showed that the detection rates were significantly higher than chance for 46, 48 and 47 out of 53 tested leads at the 1.45, 2.14 and 2.62 mm misplacement levels, respectively. Note that the number of tested misplacements per lead varied since leads had different numbers of possible misplacements at the given level.

### Mapping of power in other bands

For the theta band, the bipolar model was more informative than the monopolar and the channel-based mapping: Wilcoxon signed-rank on the model’s residuals, *p* < 0.005 and *p* < 0.005, respectively, with Holm–Bonferroni correction for the total of six tests; the same was observed for the lead-level correlations, see Fig. 4*, panels A* and *B.* For the high gamma band, the bipolar model also outperformed the monopolar model at both group and lead levels (Wilcoxon signed-rank *p* < 0.005 and *p* < 1e-6, respectively). However, the channel model was estimating the gamma band power comparably (Wilcoxon signed-rank *p* = 0.59 and *p* = 0.47, respectively), and the channel effect was also evident in the correlation plot of bipolar mapping. For the alpha band, the correlation was very weak: *r* = 0.13, *p_perm_* = 0.054 and *r* = 0.10, *p_perm_* = 0.133 for the bipolar and “monopolar” models, respectively, see *Fig. S8.* Its mapping was considered non-informative and was not analyzed further.

In contrast to the beta band, the spatial mapping of the theta and gamma band power revealed distributions peaking outside of the STN, see Fig. 4, *panels C* and *D*. For the theta band, the model assigned higher scores to channels dorsal to the STN (especially evident for the intralevel channels). Detection rates of the theta-based model tended to be lower than those of the beta band model: 36/57, 40/57 and 42/57 leads with the detection rate significantly above chance at the misplacement levels of 1.45, 2.14 and 2.62 mm, respectively, also see Fig. 3F. For the high gamma band, the mapping identified distinctly different locations of the highest model score for interlevel and intralevel channels, with both located dorsal to the STN. Its detection rate was significantly above chance for 28/48, 29/48 and 26/48 leads at the misplacement levels of 1.45, 2.14 and 2.62 mm, respectively, also see Fig. 3F. The number of tested leads differed across the bands due to the exclusion of leads with inverse self-correlation.

**Figure 4:**
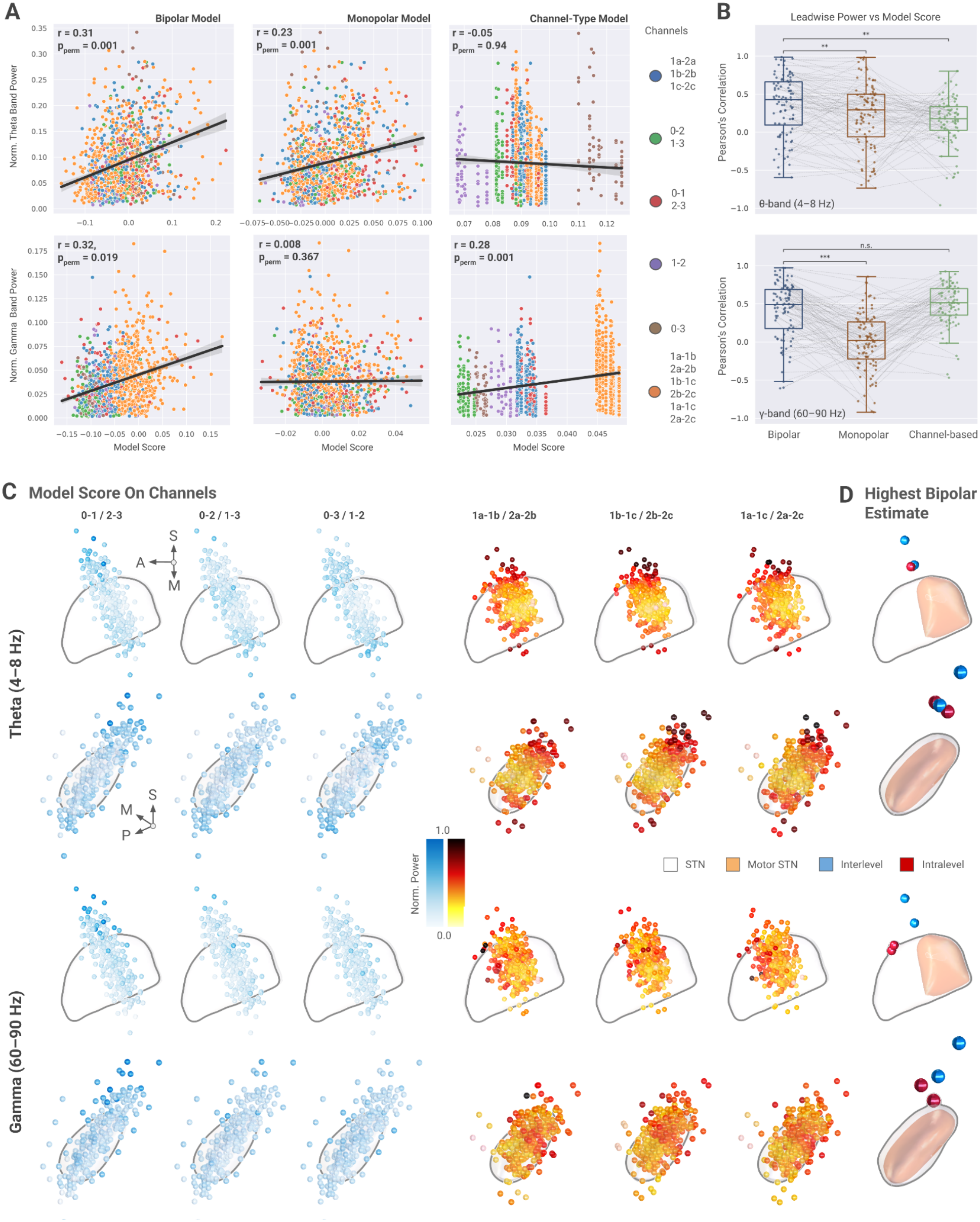
Spatial mapping of theta and high gamma band power recorded via 101 STN-DBS leads in 57 Parkinson’s patients. **A:** Group-level correlation of the band power and the corresponding model scores computed in the 10-fold cross-validation. For comparison, correlations obtained based on the “monopolar” and “naive” channel-based mapping are shown. **B:** Correlations of recorded power and the corresponding model score across each lead’s channels based on the bipolar, monopolar and channel models (computed in the 10-fold cross-validation; ** p-value < 0.01 and *** p-value < 0.001 of the Wilcoxon signed-rank test were computed using Holm–Bonferroni correction for two tests across three frequency bands. **C:** Location of bipolar channels (two spatial points per channel) color-coded by the normalized estimated power. **D:** Location of bipolar channels with the highest estimated power. The localization outside the STN (the outlined volume) suggests that the standard lead placement might not be optimal for a treatment based on these power bands.

## Discussion

In this study, we proposed a novel concept that allows direct spatial mapping of bipolar LFPs. We developed and validated the concept using synthetic sources and then demonstrated its application for DBS. Specifically, we mapped LFP power of the canonical frequency bands in the STN-DBS cohort of 57 patients with chronic state recordings acquired via the implanted system. Furthermore, we provided an open-source implementation of the concept that allows not only to reproduce the presented results but also to apply it to other LFP datasets.

### Spatial mapping across frequency bands

Mapping of the beta power revealed the largest gradients for bipolar interlevel and intralevel recordings across the dorsolateral STN, see Fig. 2D. While this finding was expected and in accordance with previously published studies ^6,16–20^, it further confirmed the model’s ability to recover a physiologically plausible spatial distribution of LFPs. Crucially, since the reference space is explicitly represented in the model, this distribution could be evaluated for an arbitrarily selected reference, e.g., the motor STN. The referenceless “monopolar” model, on the other hand, performed worse (see Fig. 2B and Fig. 3A), potentially due to an oversimplified spatial assumption. It is important to note that 15 bipolar channels in the BrainSense™ Survey are not independent: with a total of eight contacts per lead, there are only seven degrees of freedom. However, we intentionally decided to include this redundancy in the model to allow “symmetric” spatial sampling and reduce channel noise.

Since the band power was normalized to the total power within each channel, the mapping reflects variance in the shape of the power spectra and not the raw power. In the *post hoc* analysis, a strong and inverse correlation was observed for the beta and theta power (*r* = -0.79), which mapping was distinctly more dorsal. This inverse correlation is, however, not surprising given the applied normalization. For the alpha band, the mapping performance was low, indicating no specific spatial localization, which was also reported previously ^18,21^. For the high gamma band, the channel type had a degree of correlation with the measured power (*r* = 0.28, *p_perm_* = 0.001), with intralevel channels recording higher power. The bipolar model also encoded this dependency, see Fig. 4A. Investigation of this phenomenon is beyond the scope of this project, but it should be conducted in future studies focusing on the high gamma band.

Among the analyzed frequency bands, only the beta power had a clear mapping to the STN. This corroborates findings of intraoperative and acute recordings that elevated beta is a biomarker specific to the STN in the DBS- and medication-off state ^18,21–23^ and demonstrates it for the chronic state. Consequently, elevated beta power might be used to confirm contact placement within the STN.

### Utility of spatial mapping

Adjacency of beta power estimates between the leads (encoded by a correlation across the ring channels) was strongly associated with their spatial relation: lead pairs with a higher adjacency score were located closer to each other (*r* = -0.69, *p_perm_* = 0.009). While this was not surprising, since the spatial mapping was based on the lead localizations, it further confirmed the non-spurious spatial nature of the beta power mapped within the cross-validation strategy. Furthermore, the adjacency scores correlated with the mapping scores (see Fig. 3C), encoded by a correlation of the model scores and the actual signals across the ring channels, indicating the generalization property of the spatial model. Note that the correlation is not simply driven by the model estimate: even with inversely self-correlated leads kept, the correlation was *r = 0.48* (*p_perm_* = 0.001), while a random signal would yield no correlation. Based on this spatial information encoded by the model, we developed a misplacement detection algorithm. By analyzing the adjacency and mapping matrices, the algorithm could identify (virtually) introduced misplacements for the majority of the leads. Although the inversely self-correlated leads were not tested, their recordings were used for the spatial mapping and hence informed the model scores of the remaining leads. Among the power bands, per-lead statistics showed the highest identification rate for the beta band model. Future studies could investigate how mapping of different frequency bands can be combined for more informed lead identification.

Modern DBS systems allow measurement of electrophysiological biomarkers *in situ*, without relying on any models. However, spatial mapping can be thought of as a form of regularization (see Fig. 2E) that might facilitate surgical and programming strategies. Given that beta power might fluctuate across channels over time ^24^ and depending on the motor state ^25^, the regularized spatial map might additionally inform selection of channels for chronic recordings and adaptive programming. For example, mapping can be done based on signals recorded across channels of the analyzed lead, possibly with data acquired over different sessions. This map can then be sampled by each contact to determine the best candidate for chronic stimulation using the regularized statistical model rather than a raw measurement. Additionally, this selection can be informed based on the pre-computed “group-level” statistical map: in this case, the DBS system does not need to have recording capabilities at all. Such statistical maps can also help to identify anomalous recording profiles, i.e., leads which readout across channels strongly contradicts the expected signals. In turn, this may be indicative of wrong lead localizations, hardware issues or actual atypical electrophysiological patterns.

The proposed concept of bipolar LFP mapping and its implementation are applicable to different signal modalities (frequency bands, peak power, event counts, binary markers, etc.) and different procedures, including responsive neural stimulation and stereoelectroencephalography (SEEG). The latter is commonly reviewed in a bipolar montage of adjacent contacts, often exceeding 150 pairs ^26^. Understanding the spatial distribution of such high-volume data is challenging. Therefore, their mapping and anatomical contextualization might be beneficial. This is especially relevant for subcortical structures, for which SEEG trajectory planning is not straightforward, and where surgical and neuromodulatory treatment might be spatially more confined in comparison to cortical interventions. Furthermore, the orientation of sources in subcortical structures is more irregular than in cortical regions ^27^, and the bipolar mapping with its weaker assumption on source orientation (see *Suppl. Material: Bipolar Maps*) might yield more accurate spatial representations.

To anatomically contextualize mapping results and present them in an easily accessible format, BSS-mapper generates an HTML report (see *Suppl. Material: Mapping Report*). Depending on the mapping task, this report might contain information on correlations of recorded signals versus model scores, misplacement detection test and 2-D and 3-D visualization of recording fields and statistical maps referenced to lead contacts.

### Considerations for Bipolar LFP Mapping

The performance of the spatial mapping presented in this study depends on several hyperparameters, namely, dimensions of the analyzed domain, voxel resolution, high-pass field/exposure thresholds and *N-map* thresholds (to avoid spurious model fits on sparsely sampled regions). In this study, we determined these hyperparameters in a data-driven fashion, using synthetic sources and channel coordinates from the analyzed cohort (see *Suppl. Material: Bipolar Maps*). In general, these values might vary depending on the lead design (contact spacing, number of contacts, contact geometry) and the lead distribution (target-specific or brain-wide). Importantly, these hyperparameters also determine the model’s processing time that scales quadratically with the analyzed number of voxels.

The mapping results of the synthetic sources confirmed the ability of the proposed voxelwise-referenced differential maps to recover bipolar LFP recordings, see *Suppl. Material: Bipolar Maps.* The obtained results could be easily interpreted in the context of bipolar configurations, facilitating planning of optimal trajectories and channel selection for chronic recordings. Combining these factors with the ease of deployment and applicability to different signal types and frequency bands, renders this concept appropriate for spatial mapping of various bipolar LFP data. Note that we deliberately avoid the terms “source reconstruction” and “source localization” as the nature of our analysis is conceptually different from those applied in the EEG/MEG/SEEG source reconstructions. Furthermore, our method does not elaborate on the nature of the analyzed LFPs. Instead, it describes statistical spatial mapping of bipolar recordings of these LFPs, providing clinically relevant information, which, however, should be interpreted with caution from the biophysical point of view.

In this study, we opted for a simple analytical approximation of recording fields (see *Fig. S1*). In contrast to volume conductor modeling, this approximation only requires the coordinates of the channel’s contacts, disregards their geometry and produces spherical monopolar recording fields. The shape is, however, partially corrected when these fields are mutually subtracted to describe a bipolar recording. Analyzing impedances acquired alongside the recordings, we noted a large variance that could not be explained by the tissue segmentation and contact geometries (see *Fig. S9*). Therefore, a volume conductor model would not comprehensively describe the biophysics underlying the recorded voltage. The analytical approximation also ensured methodological consistency with the “monopolar” approach, where the abstract recording field is placed at the geometric center of the channel, and no actual contact geometry is used. Future work should address the discrepancy in measured and modeled impedances for a more accurate representation of recording fields.

Although the presented methodology captured more variance in the recordings than the previously used “monopolar” approach, the overall performance was still moderate. Other major sources of variance could be related to non-spatial factors, such as pathophysiological state ^19^ and channel impedance ^28^. Furthermore, only six (ring) bipolar channels were used to compute correlation profiles and matrices, limiting the spatial encoding for the misplacement detection. Finally, despite the meticulous assessment of the recorded data, we still cannot completely rule out artifactual contamination. ECG-like artifacts were frequently observed in the analyzed DBS cohort, and data from 44% of recordings (and 10 patients) had to be discarded. Future studies should investigate the artifact phenomenon on the hardware level and design countermeasures.

## Data Availability

The project’s code is available at https://github.com/Kinway25/BSS-mapper.git. The clinical data used in this study are available from the corresponding author upon reasonable request.

## Competing Interests

J.R. reports a relationship with Medtronic that includes: speaking and lecture fees. A.A.K. reports a relationship with Medtronic that includes: consulting or advisory, speaking and lecture fees and travel reimbursement. A.A.K. reports a relationship with Boston Scientific Corporation that includes speaking and lecture fees and travel reimbursement. A.A.K. reports a relationship with Ipsen Pharma GmbH that includes speaking and lecture fees and travel reimbursement. The remaining authors report no competing interests.

## Funding

This project was funded by Deutsche Forschungsgemeinschaft (DFG, German Research Foundation)—Project-ID 424778381—TRR 295. J.K.B. and M.S.T. are fellows of the BIH-Charite Junior Clinician Scientist Programme funded by Charité—Universitätsmedizin and Berlin Institute of Health (BIH).

## Notes

### Author Declarations

Ethics committee of Charité Universit ätsmedizin Berlin gave ethical approval for this work.

