## Supplementary Material for "Mapping Local Field Potentials of Bipolar Subthalamic Recordings"


### Bipolar Maps

This section elaborates on the methodology of the proposed concept for spatial mapping of bipolar recordings and demonstrates its performance on synthetic sources defined for the analyzed STN-DBS cohort.

#### Recording fields

To describe the spatial extent of recorded local field potentials (LFP), further referred to as “recording fields”, we use the principle of reciprocity proposed in [1] and adapted to DBS and SEEG problems [2,3]. This principle allows a simple definition of a contact’s recording sensitivity for a current dipole source at location $x$: it is the electric field generated at position $x$ by a unit current passed between the contact and a remote ground. The recorded signal depends on the dipole’s orientation relative to this field. However, the orientation of subcortical sources is difficult to assess, therefore we express the spatial sensitivity of the bipolar channel as the difference of the corresponding electric field magnitudes $|\boldsymbol{E}|$ produced at $x$ by contacts *I* and *II*:

$$
\begin{aligned}
\omega^{I}(x) &= max(|\mathbf{E}^{I}(x)| - |\mathbf{E}^{II}(x)|, 0) \\
\omega^{II}(x) &= max(|\mathbf{E}^{II}(x)| - |\mathbf{E}^{I}(x)|, 0)
\end{aligned}
$$

*Eq. 1.*

The metric effectively splits the domain into two regions sensed by either contact of the channel. Recording field values depend on the volume conductor model (VCM) and on the electrode-tissue interface impedance, with both factors subjected to uncertainties of *in vivo* recordings. Therefore, a recording field should not be considered as an exact spatial representation of the recording, but rather as its shape and relative magnitude approximation. Given the complexity and nuances of the LFP phenomenon [4], especially for subcortical structures, we intentionally opted for these simplified assumptions. Importantly, our study does not address the source reconstruction problem, and its findings do not elaborate on the nature of the analyzed LFPs. Instead, it describes spatial mapping of bipolar LFP recordings, providing clinically relevant information, which, however, should be interpreted with caution from the biophysical point of view.

Practically, VCMs that are used to estimate electric fields generated by DBS can be “inverted” to approximate the spatial extent of local field sources that can be “seen” by a recording contact. For simple homogenous VCMs, one can use an analytical solution of the static formulation of Laplace’s equation ($\Delta\phi = 0$). In this study, we solve the analytical model in a homogeneous medium enclosed between two spheres of a = 0.65 mm and A = 300 mm radii at 1.0 and 0.0 V, respectively, approximating the recording contact and the externalized grounding.

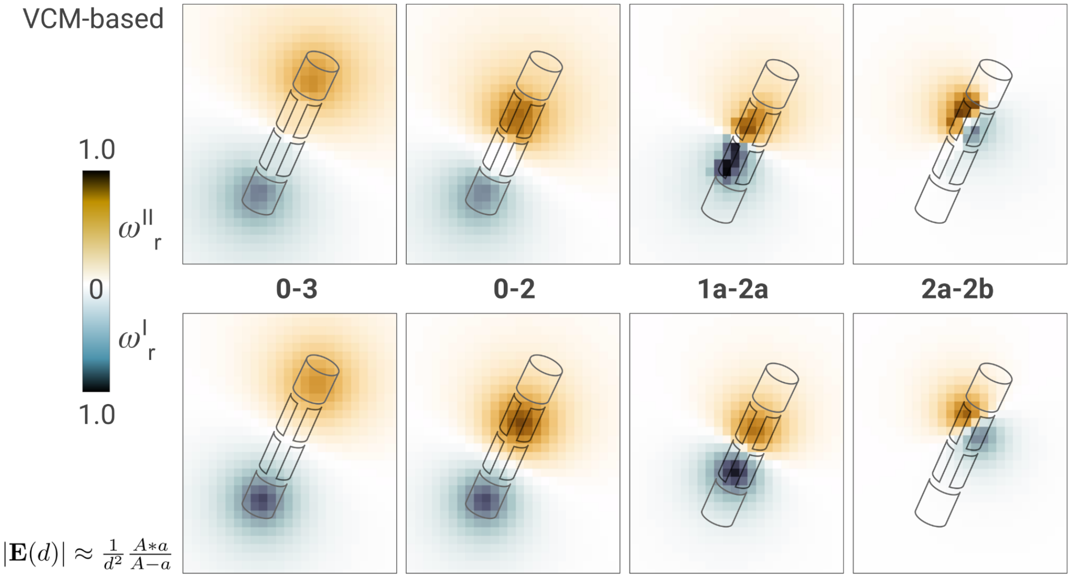


***Figure S1:*** *Bipolar recording fields for different channels of a directional DBS lead. Top row: recording fields computed based on the reciprocity theorem in a volume conductor model. Bottom row: its analytical approximation. Note that these recording fields are mutually cancelled in the middle of the channel assuming that both contacts record similar signals from this area. Additionally, this partially corrects for the geometric mismatch between contacts and the analytical spherical approximation.*

### Differential maps

Spatial variance of recording fields and magnitudes of the corresponding signals (denoted as $\boldsymbol{\Delta S}$ to emphasize the bipolar nature of these recordings) can be leveraged to describe the spatial distribution of the signal. Importantly, in comparison to remotely referenced recordings, bipolar channels of closely located contacts practically allow acquisition of “cleaner” and more localized signals [5,6]. However, the “reference” is not fixed across such bipolar recordings. This means that a simple voxelwise statistic of the recording field versus recorded signals would not be suitable as it disregards the variance in the reference position. One way to address this issue is to re-reference recordings to one contact. However, this approach is not applicable for group-level (multi-lead) analyses, where the reference is again subjected to the spatial variance. Therefore, we developed a novel strategy that allows a comprehensive mapping of bipolar recordings. Instead of assuming some “stationary reference”, we compute voxelwise statistics iteratively assuming each voxel as a reference weighted by its recording field value. In particular, setting a reference to voxel $i$, we estimate a signal in voxel $j$ by computing a correlation of their corresponding recording field values $\omega^{\mathbf{I}}_{\mathbf{i}}$ and $\omega^{\mathbf{II}}_{\mathbf{j}}$ (recording weights) with $\boldsymbol{\Delta S}$ across all recordings:

$$r_{i,j} = r\left(\boldsymbol{\omega}_{\boldsymbol{i}}^{\boldsymbol{I}} \boldsymbol{\omega}_{\boldsymbol{j}}^{\boldsymbol{II}},\ \boldsymbol{\Delta S}\right)$$ *Eq. 2.*

The weighting accounts for the fact that individual voxels have a different exposure across the recordings (see *Fig. S2, panel A*). The assumption here is that a higher correlation should be observed when one part of the channel is close to the source, while the other is distant to it. Computing this correlation for every pair involving voxel $i$ yields an $r$-map that reflects the spatial distribution of the signal (difference) from the perspective of voxel $i$. Note that the test creates spatially mirrored maps, i.e., $r_{i,j} = r_{j,i}$ (see *Fig. S2, panel B*), hence it is not important which exact voxel is considered “the reference”. It is, however, crucial to use recording weights from the counterpart recording fields, since the recorded signal reflects the difference between these counterparts. For non-tested pairs (see *Practical Considerations*), we assume null $r$-values, i.e., they do not contribute to the model estimates.

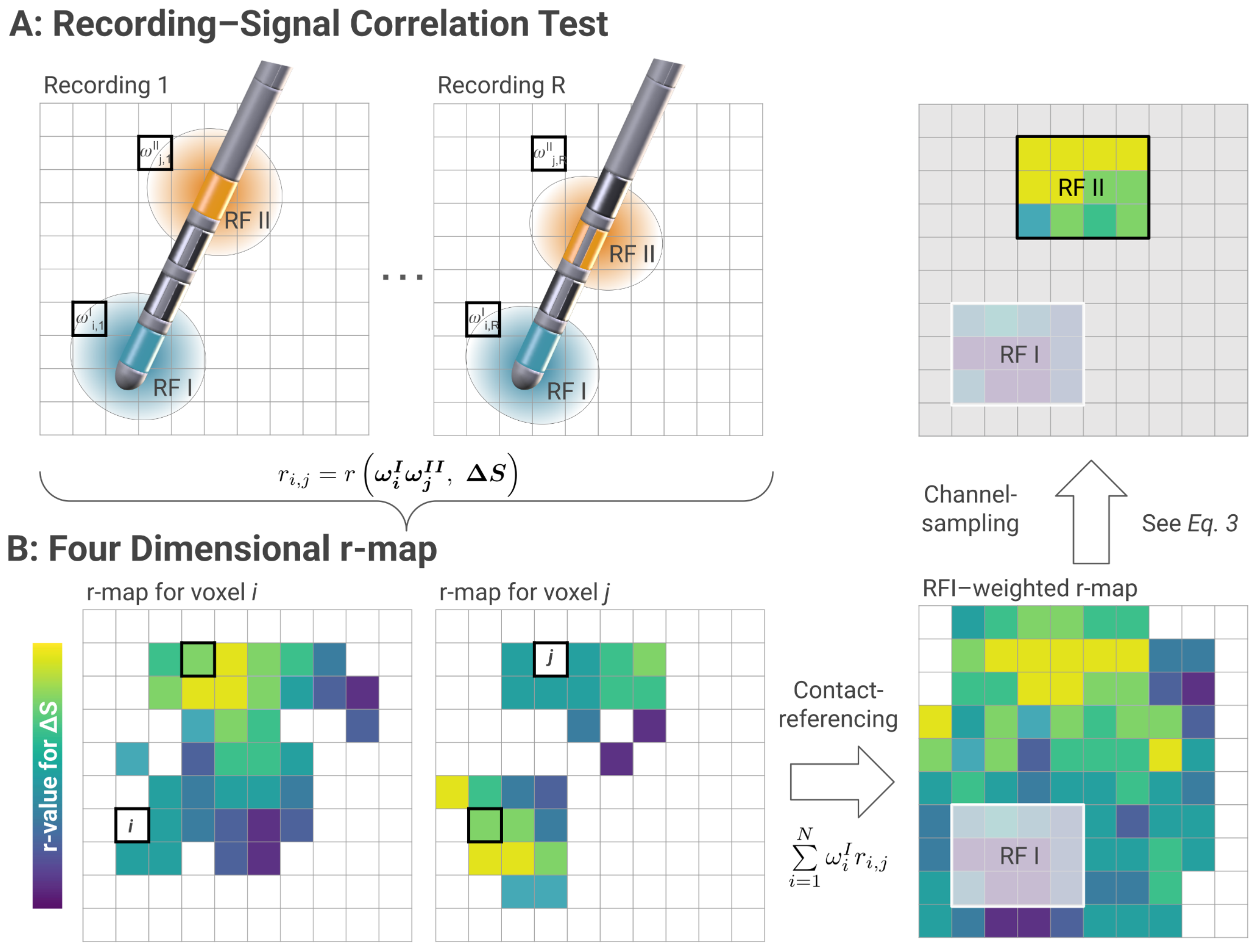


***Figure S2:*** *Statistical spatial mapping of bipolar recordings.* ***A:*** *Each recording is described by two recording fields. While these fields are continuously distributed, voxels farther away from the contacts have negligibly small recording weights, e.g.,* $\omega^{II}_{j,R}$ *in recording R. Thus, their contribution to the signal is low, which is reflected by the weighting factor in the correlation test.* ***B:*** *Computing correlations across voxels in the pairwise fashion produces pairwise symmetric (mirrored) maps, see voxels i and j. Note that*

*many voxels are empty, i.e., they are not analyzed due to insufficient number of recordings with considerable recording weights. This restriction is necessary to avoid overfitting of the model on the voxels with a low recording exposure. Sampling of the 4-D r-map by one recording field yields a 3-D contact-referenced r-map, whose sampling by the second recording field provides a signal estimate for the bipolar channel.*

By summing up r-maps of individual voxels, weighted by their recording field values for one contact, we obtain a contact-wise referenced r-map. Such a differential map reflects a distribution of the signal (difference) in relation to the activity recorded by the contact. Finally, when this map is voxelwise multiplied by the recording field of the second contact, we obtain a model-based score/estimate of the bipolar LFP recording

$$\Delta S_{\mathrm{rec}} \approx \Delta \tilde{S}_{\mathrm{rec}} = \frac{\sum\limits_{j=1}^{N} \left( \omega_{j,\mathrm{rec}}^{II} \frac{\sum\limits_{i=1}^{N} \omega_{i,\mathrm{rec}}^{I} r_{i,j}}{\sum\limits_{i=1}^{N} \omega_{i,\mathrm{rec}}^{I}} \right)}{\sum\limits_{j=1}^{N} \omega_{j,\mathrm{rec}}^{II}}$$

*Eq. 3.*

The computed differential r-maps might also be used to inform theoretically optimal recording sites. This is done by computing *Eq. 3* for two arbitrary recording fields, where one is “slid” across the reference voxel space, and the other across the corresponding r-maps.

### Practical considerations

Using *Eq. 2* to create a model might be computationally expensive as it requires $VxV$ tests, where $V$ is the number of voxels in the region of interest. However, the number of tests can be halved if we only consider the larger recording weight pair $\omega^{I}_{i} \omega^{II}_{j}$ (and discard the “flipped” case $\omega^{II}_{i}\ \omega^{I}_{j}$). Furthermore, voxels that have low weights across most of the recordings can and should be discarded prior to the analysis to avoid model’s overfitting. Practically, this allows a considerable truncation of the original $V$-space to the subspace with $N$ voxels ($N \in V$). Moreover, *Eq. 2* should not be computed for voxel pairs whose product $\omega^{I}_{i}\ \omega^{II}_{j}$ is low across most of the recordings in order to avoid poorly informed correlation tests. This leads to “empty” voxels in the r-maps, see *Fig. S2, panel B.*

Note that other statistical tests were implemented as well, namely, a weighted T-test and covariance-based metrics. No matter which statistic is used, the key factor is that the exposure (the weight, the probability, etc.) is described by both recording fields, and the reference has an explicitly defined position in space.

### Technical details

Apart from the space truncation, all elementwise operations in provided equations were substituted by matrix-vector multiplications computed on a GPU (CuPy [7]) to speed up the analyses. Nevertheless, to facilitate computations on different hardware, we also implemented a CPU-based parallelization. All code necessary for the analyses was implemented in Python (https://github.com/Kinway25/BSS-mapper.git). All computations were conducted on AMD® Ryzen Threadripper Pro 4.0–5.3 GHz x 32 CPUs with NVIDIA GeForce RTX 4090, 24.0 GB VRAM and 256.0 GB of RAM.

### Synthetic sources in group-level analysis

Prior to the clinical data analysis, we conducted an exploratory investigation that used topography of the clinical measurements, described by lead localizations, but with signals computed based on the recording field overlap with “synthetic” sources. This allowed us to evaluate theoretical performance and interpretability of the derived differential r-maps. In particular, we considered four cases: a midline source, a lowline source, a sideline source and a source defined by the “sweetspot” for STN-DBS in Parkinson’s disease [8,9], see *Fig. S3*. These cases were chosen to evaluate the model's ability to recover (synthetic) ground truth for sources of different location and shape. Assuming a unit source, the bipolar signal was computed as

$$\Delta S_{\text{rec}} = \left| \frac{\sum\limits_{i=1}^{K} \psi_{i,\text{rec}}^{I}}{\sum\limits_{i=1}^{V} \psi_{i,\text{rec}}^{I}} - \frac{\sum\limits_{i=1}^{K} \psi_{i,\text{rec}}^{II}}{\sum\limits_{i=1}^{V} \psi_{i,\text{rec}}^{II}} \right|$$

, *Eq. 4*

with only voxels located at the source ($K \in V$) contributing to the signal and defined by their “monopolar” recording fields $\psi^{\text{I}}_{\text{i}}$ and $\psi^{\text{II}}_{\text{i}}$ (without the mutual subtraction). For the lowline and midline sources, only interlevel channels were considered; for the sideline – only intralevel channels, and both types were used for the “sweetspot” source. To address possible overfitting of the high dimensional voxel-based model, the analysis was conducted using a 10-fold cross-validation design; results are presented in *Fig. S4*.

Model performance varied across the hyperparameter space (see *Fig. S4, panel A*), with the marginal sources (the lowline and the sideline) fitting better without thresholding. The two best performing sets of hyperparameters were tested on the real data, and no high-pass thresholding was used in the final model. Furthermore, in preliminary tests, the voxel resolution (in the range of 0.5 – 1.0 mm) and the domain dimensions (20.0 – 30.0 mm) did not have a considerable effect on the model accuracy and were fixed to 0.75 mm and 25.0 mm, respectively.

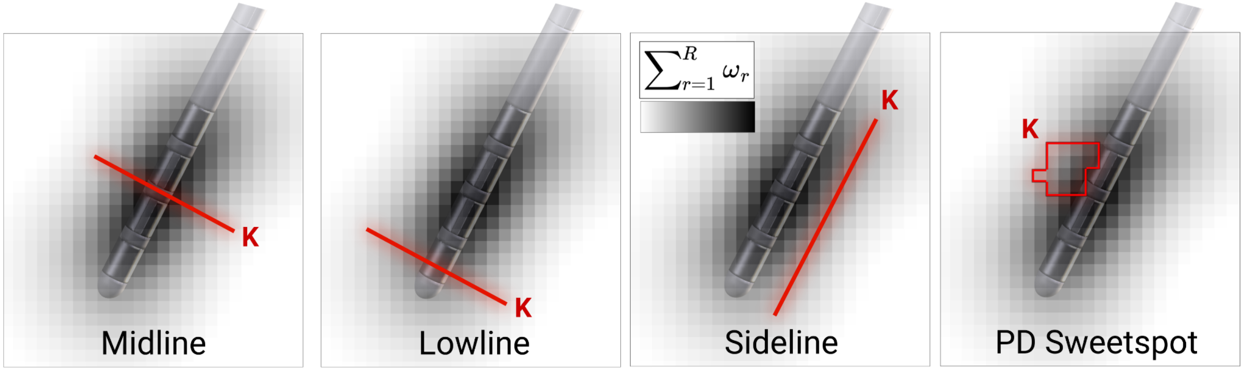


***Figure S3:*** *Synthetic sources tested in the analyzed cohort of STN-DBS patients. Four spatially distinct sources were considered with the heat map showing a voxelwise summation of all recording fields. For a visual reference, the cohort-average lead placement is depicted. Only voxels within the source space K were contributing to the synthetic recordings in Eq. 4.*

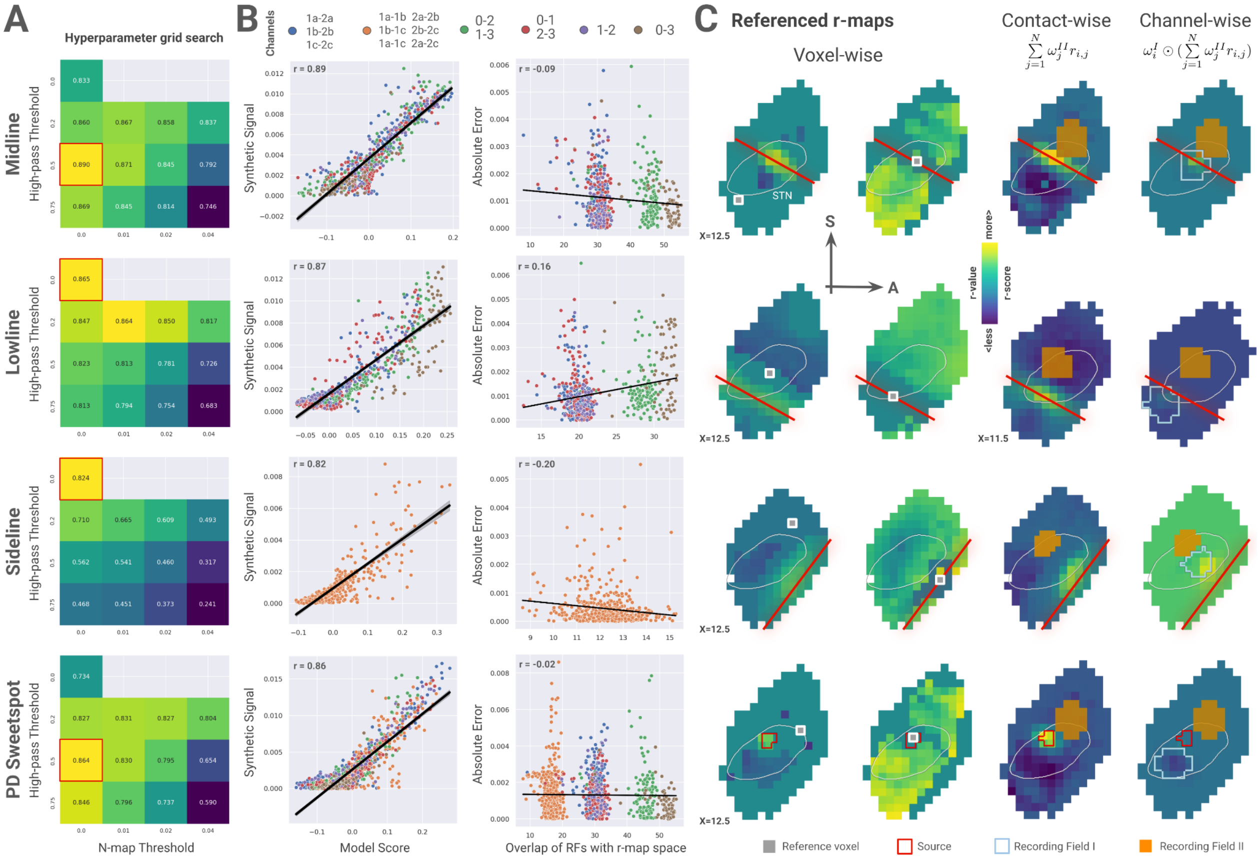


***Figure S4:*** *Spatial mapping of bipolar recordings for synthetic sources.* ***A:*** *To evaluate the effect of hyperparameters on model performance, a grid search was applied. The hyperparameters are the high-pass threshold, below which recording field values are set to zero, and the N-map threshold, i.e., a minimal number of recording fields whose weight in the voxel is above the high-pass threshold. The performance was evaluated by Pearson’s correlation of the signals with the corresponding model scores computed in a 10-fold cross-validation; the best configurations (highlighted in red) were used in the*

*subsequent analyses. **B:** Pearson’s correlations of the signals with the model scores (permutation-based $p < 1e\text{-}3$ for all sources), and the corresponding errors with model overlap (computed by integrating the recording field within the binary mask of the differential map). Across the sources, there was no clear trend between the errors and the overlap degree, implying that recordings at the domain’s margins were encoded comparably well by the spatial model. **C:** Different 3-D representations of the differential maps depending on the referencing strategy. For each voxel in the region of interest, an r-map is shown that describes the distribution of the signal in relation to this reference voxel. A voxelwise summation of these voxel-referenced r-maps, each weighted by the corresponding values of the recording field of one contact, yields a three-dimensional contact-referenced r-map. This map describes the distribution of the signal in relation to this contact. It is then sampled by the recording field of the other contact in the channel in order to obtain that channel’s signal estimate, see Eq. 3. The analyzed synthetic sources are depicted in red.*

An expectedly strong correlation was observed for all synthetic sources (*Fig. S4, panel B*). Analysis of model errors did not reveal a clear dependency on the recording field overlap with the differential statistical maps. Nevertheless, the strongest (inverse) correlation was observed for the sideline, indicating limited performance for sources located at the domain’s margin.

The spatial representation of these differential maps can be viewed on a different referential level. Signal change can be shown from the perspective of each (reference) voxel in the analyzed space, see *Fig. 2, panel C* and *Fig. S4, panel C*. When the reference voxel is not at the source, the map peaks near the source. On the other hand, when the reference voxel is close to the source, the map is spatially unspecific. This phenomenon is also evident in the contact-wise referenced maps, and it reflects the fact that a bipolar recording of the same pole yields the highest signal when one contact is located near the source while the other is further away from it. To estimate the recorded signal, the contact-wise referenced map is sampled by the second contact of the channel using a voxelwise multiplication and integration, see *Eq. 3*. Note that a 4-D bipolar map is spatially mirrored by definition (see *Eq. 2*), and it does not matter which recording field is assumed as the reference when estimating the signal.

A *post hoc* check of model performance on noisy synthetic signals was conducted after spatial mapping of clinical data. Twenty random realizations of Gaussian noise with a standard deviation twice that of the synthetic signal were added. Within the 10-fold CV, their spatial mapping at this noise level yielded correlations of the noisy signal with its estimate that were comparable to the correlations observed for actual recordings ($r \approx 0.3$, see Table S1). However, correlations of this estimate with the original synthetic signals remained moderate to strong. This implies that the model might recover signals better than indicated by the correlations computed on the clinical data.

Table S1: Recovery of noisy synthetic sources. All values are reported for 20 random samples (mean ± SD).

| Correlation/Source | Midline | Lowline | Sideline | PD Sweetspot |
|---|---|---|---|---|
| Noisy Signal vs Estimate | 0.27 ± 0.05 | 0.34 ± 0.05 | 0.31 ± 0.05 | 0.28 ± 0.04 |
| Signal vs Estimate | 0.62 ± 0.04 | 0.76 ± 0.04 | 0.68 ± 0.05 | 0.60 ± 0.03 |
| Signal vs Noisy Signal | 0.45 ± 0.03 | 0.44 ± 0.04 | 0.45 ± 0.03 | 0.46 ± 0.02 |

### Misplacement Analysis

For misplacement detection, a conditional null model was created based on the linear regression of signals on model estimates (across all leads except the tested one). The obtained coefficients and randomly sampled residuals were then used for a bootstrap simulation ($N = 5000$) of expected signals across channels for this lead (6x1 vector). Based on these simulated signals, an expected mapping score with each lead was computed. Next, an estimate of the mapping score was obtained based on the linear fit of the adjacency and mapping matrices (composed of adjacency and mapping scores across all other leads). Finally, the misplacement score was computed as the root mean squared difference between the expected mapping score and the estimated mapping score, normalized by the standard deviation of the residuals from the linear fit. Here the larger score means lower agreement between the recorded signal profile and its model estimates. Doing this for each bootstrap replicate yielded a null distribution for the tested lead, see *Fig. S5*.

To simulate a misplacement, the model score of the tested lead was set to the model score of another lead located at a specified minimal distance. Its adjacency, mapping and estimated mapping scores were recomputed, yielding a new misplacement score. If this score was larger than 95% of the bootstrap samples, the misplacement was considered detected. This procedure was repeated for every possible lead combination at the specified minimal distance; the total number of misplacements per lead was highly variable, see *Fig. S7*. For the synthetic sources, the binomial test against the chance detection (5%) was significant for all leads at all misplacement levels. At 2.14 mm, the mean detection ratio was 87.2%, 63.9%, and 80.7% for the midline, lowline and sweetspot sources, respectively.

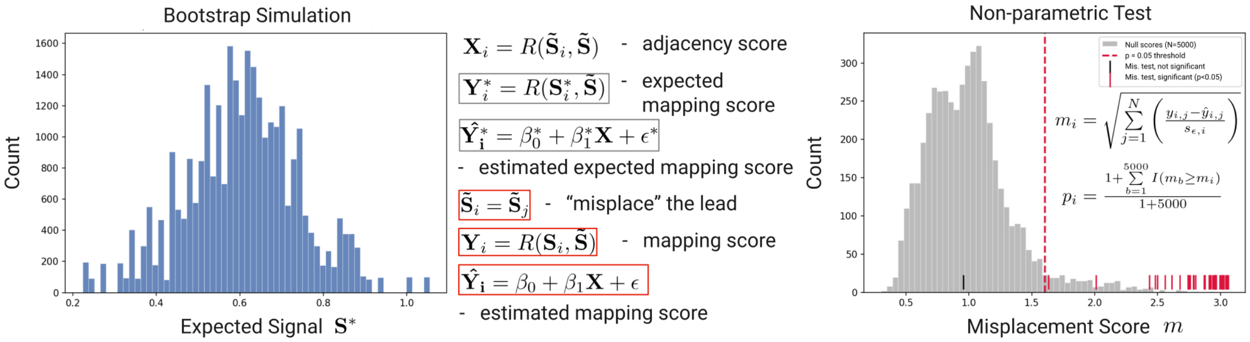


***Figure S5:*** *Bootstrap-based non-parametric test of lead misplacement. Highlighted in red are “misplaced” samples.*

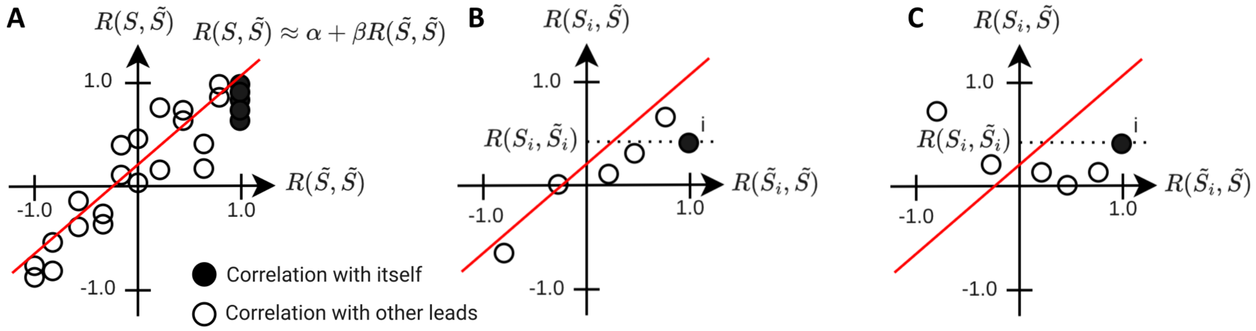


***Figure S6:*** *Evaluation of recordings’ spatial consistency. A linear model is fit based on adjacency scores (describing adjacency of the leads in the model space) and mapping scores (correlation of models scores with actual signals) across all leads (A). For the same lead, the former is equal to one by definition, while the latter has a variance due to noise and model errors. For recordings acquired with a new lead i, we compute adjacency and mapping scores against all leads and expect an alignment with the group-level trend (see panel B), quantified by the root mean square of residuals (misplacement score). If the alignment is low (as in panel C), the lead’s recording profile is considered anomalous.*

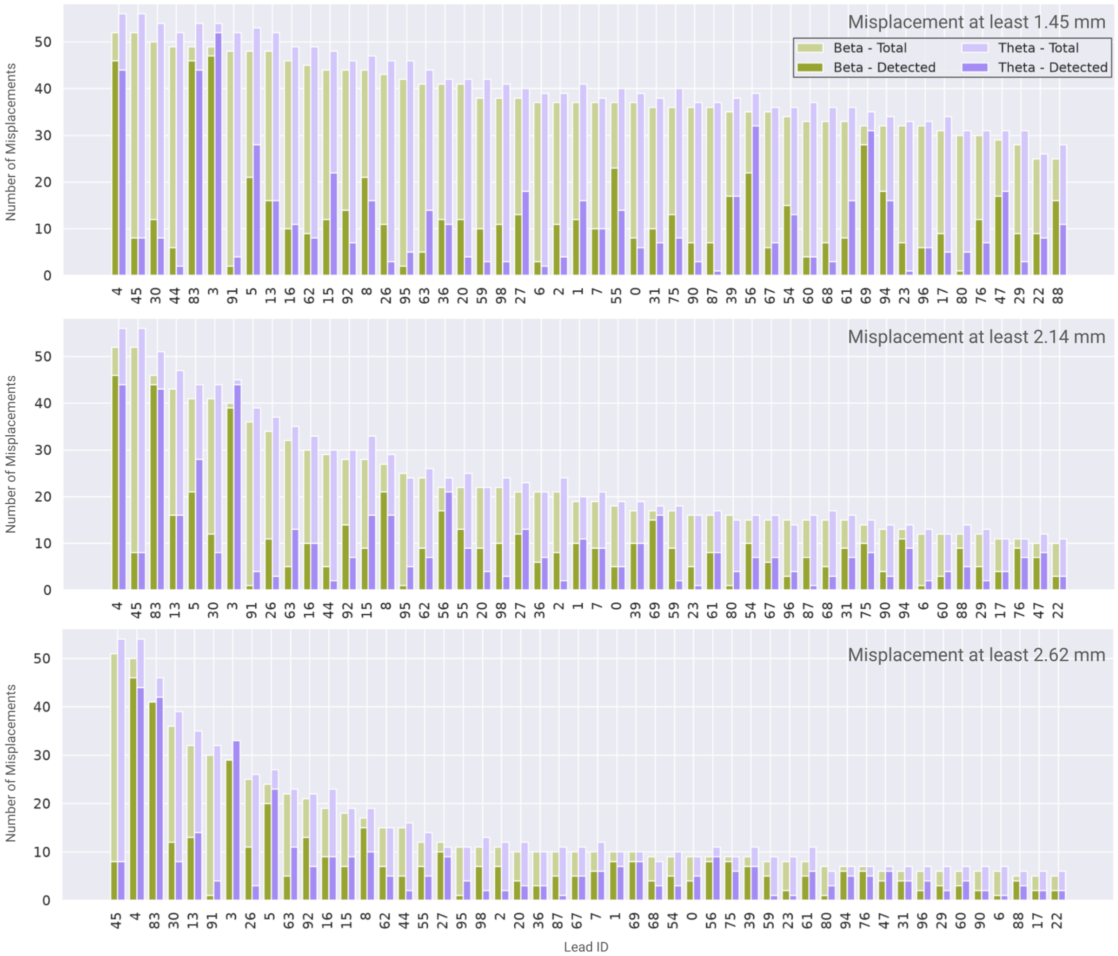


***Figure S7:*** *Number of misplacements and the corresponding successful detections per lead at the three misplacement levels. Note that the detection rate was highly variable, e.g., see leads 4 and 45.*

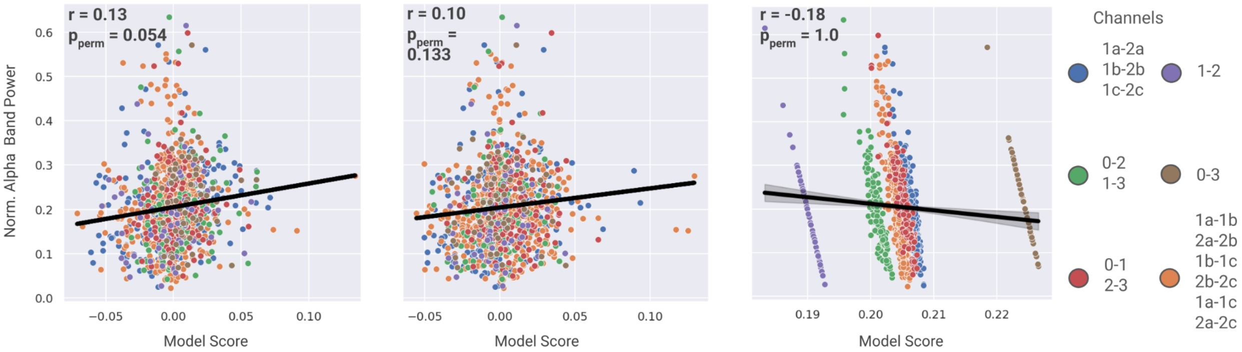


***Figure S8:*** *Group-level correlation of the alpha band power and the corresponding model scores computed in a 10-fold cross validation. For comparison, correlations obtained based on the “monopolar” and “naive” channel-based mapping are shown.*

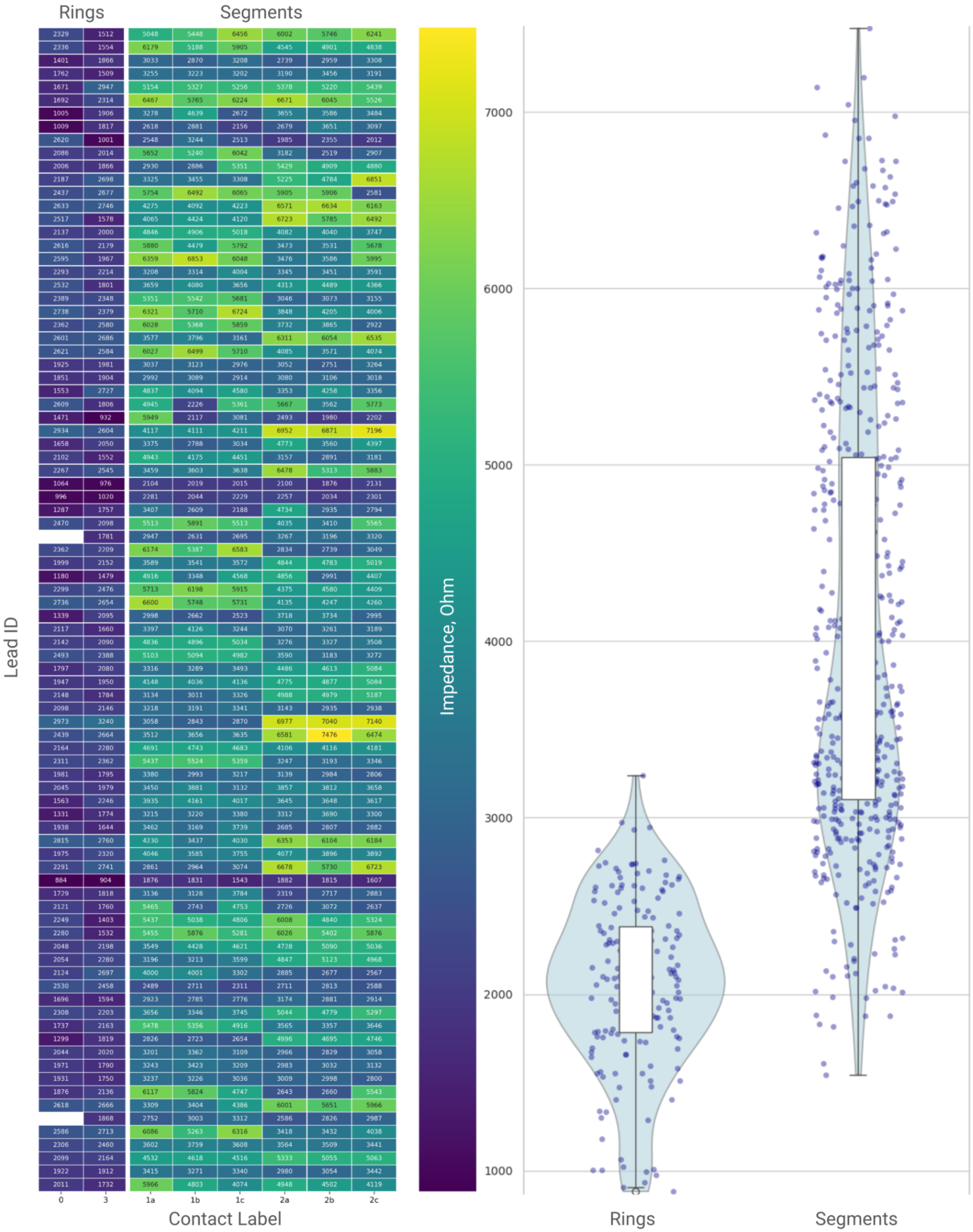



***Figure S9:*** *“Monopolar” impedances measured before the recording sessions. Note the large variance both within and across the leads.*
