## Supplementary Table I for "Mapping Local Field Potentials of Bipolar Subthalamic Recordings"

### Supplementary Table I: Cohort Data

| **ID** | Sex | Disease duration (y) | LFP recording post-surgery (m) | Included | Leads analyzed | N of Channels (Ring) |
|---|---|---|---|---|---|---|
| **1** | f | 11 | 11 | 1 | R/L | 15 (6) / 15 (6) |
| **2** | f | 4 | 12 | 1 | R/L | 15 (6) / 15 (6) |
| **3** | f | 13 | 12 | 1 | R/L | 15 (6) / 15 (6) |
| **4** | f | 17 | 12 | 1 | R/L | 15 (6) / 15 (6) |
| **5** | m | 14 | 11 | 1 | R/L | 9 (0) / 15 (6) |
| **6** | m | 18 | 12 | 1 | R | 15 (6) / NA |
| **7** | m | 5 | 12 | 1 | R/L | 3 (0) / 6 (6) |
| **8** | m | 13 | 12 | 1 | R/L | 6 (0) / 15 (6) |
| **9** | f | 6 | 16 | 0 | NA | NA |
| **10** | m | 4 | 12 | 1 | R | 15 (6) / NA |
| **11** | f | 12 | 3 | 1 | R/L | 15 (6) / 15 (6) |
| **12** | m | 7 | 3 | 1 | R/L | 15 (6) / 9 (0) |
| **13** | m | 4 | 12 | 1 | R/L | 15 (6) / 15 (6) |
| **14** | m | 8 | 12 | 1 | R/L | 15 (6) / 15 (6) |
| **15** | f | 10 | 3 | 1 | R/L | 15 (6) / 9 (0) |
| **16** | m | 14 | 13 | 1 | R/L | 15 (6) / 15 (6) |
| **17** | m | 11 | 12 | 1 | R/L | 15 (6) / 15 (6) |
| **18** | m | 7 | 17 | 1 | R/L | 15 (6) / 15 (6) |
| **19** | m | 7 | 13 | 1 | L | NA / 6 (0) |
| **20** | f | 7 | 13 | 1 | R/L | 6 (0) / 6 (0) |
| **21** | m | 4 | 13 | 1 | R/L | 15 (6) / 15 (6) |
| **22** | m | 12 | 12 | 1 | R/L | 15 (6) / 6 (0) |
| **23** | f | 11 | 12 | 1 | R/L | 3 (0) / 15 (6) |
| **24** | m | 8 | 12 | 1 | R/L | 6 (0) / 3 (0) |
| **25** | m | 3 | 12 | 0 | NA | NA |
| **26** | f | 6 | 10 | 1 | R | 9 (0) / NA |
| **27** | m | 9 | 12 | 0 | NA | NA |
| **28** | m | 15 | 14 | 1 | R/L | 15 (6) / 9 (6) |
| **29** | m | 5 | 18 | 1 | R/L | 15 (6) / 9 (0) |
| **30** | f | 10 | 13 | 0 | NA | NA |
| **31** | m | 20 | 23 | 1 | R | 3 (0) / NA |
| **32** | f | 7 | 23 | 1 | R/L | 6 (6) / 6 (6) |
| **33** | m | 15 | 12 | 0 | NA | NA |
| **34** | m | 8 | 12 | 0 | NA | NA |
| **35** | m | 7 | 3 | 1 | R/L | 3 (0) / 6 (0) |
| **36** | m | 12 | 3 | 1 | R/L | 15 (6) / 15 (6) |
| **37** | m | 14 | 12 | 1 | R | 15 (6) / NA |
| **38** | f | 8 | 13 | 1 | R/L | 6 (0) / 6 (6) |
| **39** | m | 6 | 12 | 1 | R/L | 12 (6) / 9 (0) |
| **40** | f | 3 | 12 | 1 | R/L | 15 (6) / 9 (6) |
| **41** | m | 10 | 12 | 1 | R | 15 (6) / NA |
| **42** | m | 9 | 3 | 1 | R/L | 6 (0) / 15 (6) |
| **43** | m | 6 | 12 | 1 | R/L | 15 (6) / 9 (0) |
| **44** | m | 10 | 14 | 1 | L | NA / 15 (6) |
| **45** | m | 6 | 3 | 1 | R/L | 15 (6) / 15 (6) |
| **46** | m | 15 | 12 | 1 | R/L | 9 (0) / 9 (0) |
| **47** | m | 7 | 3 | 0 | NA | NA |
| **48** | f | 9 | 3 | 1 | R/L | 6 (0) / 3 (0) |
| **49** | m | 10 | 12 | 1 | R | 6 (0) / NA |
| **50** | m | 15 | 12 | 1 | R/L | 6 (6) / 15 (6) |
| **51** | m | 14 | 12 | 1 | R/L | 9 (0) / 9 (0) |

| | | | | | | |
|---|---|---|---|---|---|---|
| **52** | m | 11 | 12 | 1 | R | 3 (0) / NA |
| **53** | f | 13 | 11 | 1 | R/L | 3 (0) / 15 (6) |
| **54** | m | 10 | 12 | 1 | L | NA / 9 (0) |
| **55** | f | 10 | 3 | 1 | R | 15 (6) / NA |
| **56** | m | 11 | 11 | 0 | NA | NA |
| **57** | m | 9 | 3 | 1 | R/L | 6 (0) / 3 (0) |
| **58** | m | 17 | 3 | 1 | L | NA / 9 (0) |
| **59** | m | 13 | 3 | 1 | R/L | 15 (6) / 15 (6) |
| **60** | f | 4 | 3 | 1 | R/L | 15 (6) / 15 (6) |
| **61** | m | 7 | 3 | 1 | R/L | 15 (6) / 15 (6) |
| **62** | f | 15 | 15 | 0 | NA | NA |
| **63** | f | 11 | 3 | 0 | NA | NA |
| **64** | m | 20 | 3 | 1 | R/L | 9 (6) / 6 (0) |
| **65** | m | 14 | 2 | 1 | R/L | 15 (6) / 15 (6) |
| **66** | m | 11 | 3 | 1 | R/L | 12 (6) / 9 (0) |
| **67** | m | 12 | 3 | 1 | R/L | 9 (0) / 9 (0) |
